# Implications of illness-induced changes in social contacts for transmission modeling and non-pharmaceutical intervention effectiveness: A case study of rotavirus

**DOI:** 10.64898/2026.12.18.26370898

**Authors:** Dehao Chen, Anne Shapiro, Jessica Ibiebele, Judy L Donald, Mark A Schmidt, Samuel M Jenness, Benjamin A Lopman, Kayoko Shioda

## Abstract

Social contacts made by infectious individuals may change substantially over the course of illness, yet transmission models for acute infections often assume constant contact patterns. We examined how incorporating illness-related changes in social contacts influences estimates of transmission parameters and non-pharmaceutical intervention (NPI) effectiveness, using rotavirus as an illustrative example. We used data from SickMix, a prospective longitudinal survey that collected social contact data from individuals of all ages with acute infection in the United States from 2024 to 2025. We developed two mechanistic transmission models: a “behavior-dynamic” model incorporating temporal changes in social contacts among symptomatic individuals and a “behavior-naïve” model assuming constant social contact patterns. We fitted both models to rotavirus gastroenteritis hospitalization rates among children under five years of age in the United States. The estimated per-contact transmissibility was 17% higher in the behavior-dynamic model (0.0270; 95% confidence interval [CI]: 0.0247, 0.0299) than in the behavior-naïve model (0.0230; 95% CI: 0.0208, 0.0254). Quarantine and isolation of symptomatic and asymptomatic infected children yielded similar reductions in hospitalizations among children under five years of age in both models (33.9% vs. 33.5% in the behavior-naïve and behavior-dynamic models, respectively). In contrast, isolation of symptomatic children alone (21.5% vs. 18.8%) and a hypothetical 50% reduction in infectiousness among symptomatic individuals of all ages (51.5% vs. 45.5%) yielded greater estimated reductions in the behavior-naïve model. Transmission models that do not account for illness-related reductions in social contacts may underestimate per-contact transmissibility and overestimate the effectiveness of certain NPIs.

## Background

Mathematical models are powerful tools to understand the transmission of infectious diseases, estimate key epidemiological parameters (such as basic reproduction number [*R*_0_]), and evaluate the impact of control measures. Because per-contact transmissibility (*β*_0_) and contact rates are key determinants of disease transmission, incorporating realistic social contact patterns into transmission models is important for obtaining reliable estimates of transmission parameters.

For chronic infections, behavior changes over the course of infection are often explicitly incorporated into transmission models. In the HIV literature, for example, behavioral changes have been linked to disease stage, diagnosis, and the use of prevention tools (Sorensen et al., 2012; White et al., 2014; Zang et al., 2020). These changes include behavioral risk compensation associated with prevention interventions, as well as reductions in sexual contact following diagnosis or seroconversion. In contrast, temporal changes in behavior are not often incorporated into models of acute infections, partly due to limited empirical longitudinal contact data (Verelst et al., 2016). As a result, transmission models for acute infections often assume that contact patterns remain unchanged over the infectious period or that symptomatic individuals are perfectly isolated (Ibiebele et al., 2026). These assumptions may yield biased estimates of *β*_0_, and consequently, downstream effects on projected intervention impacts.

To fill this data gap, the SickMix study followed individuals of all ages with acute infection in the United States and tracked their social contacts over the course of illness (Ibiebele et al., 2026). SickMix participants had steadily increased contact rates as cases recovered from the day they felt most sick (index day); contact rates two weeks after the index day were 2.0 times those on the index day.

In this study, we incorporated longitudinal social contact data during acute infection collected in SickMix into transmission models, using rotavirus as an illustrative example. We compared a model that incorporated temporal changes in contact rates during acute infection with a model that assumed constant contact rates to examine how illness-related reductions in social contacts influence estimates of per-contact transmissibility and the projected impacts of behavioral non-pharmaceutical interventions (NPIs).

## Methods

### Overview

To examine the influence of illness-associated changes in social contact patterns during acute infection on transmission model outputs, we developed two transmission models of rotavirus that differed in how social contact patterns during infection were represented. The “behavior-dynamic” model incorporated temporal changes in social contacts measured in the SickMix study, whereas the “behavior-naïve” model assumed constant contact patterns throughout infection. We fitted each model separately to rotavirus gastroenteritis (RVGE) hospitalization data among children under five years of age in the U.S. and compared the estimates of per-contact transmissibility between the two models. Using the two calibrated models, we then simulated NPIs and compared their projected effectiveness on RVGE hospitalizations between the models.

### SickMix study design and social contact data

The study design of SickMix has been described in detail elsewhere (Ibiebele et al., 2026). Briefly, the study population consisted of enrolled cases of all ages seeking healthcare services for acute respiratory infection (ARI) or acute gastroenteritis (AGE) within Kaiser Permanente Northwest, a healthcare system in Northwest Oregon and Southwest Washington, U.S. Recruitment of participants spanned from March 2024 to March 2025 with a pause over the summer (June to October 2024) due to the seasonal decline in AGE and ARI cases in the U.S. Cases were identified through International Classification of Diseases, 10th Revision (ICD-10) codes or chief complaint codes indicating AGE (diarrhea and/or vomiting) or ARI (coughing, sore throat, sneezing, runny nose, and/or difficulty breathing) symptoms. Once the eligibility was confirmed, cases were enrolled to complete a longitudinal survey on social contacts at three time points: the day when they felt most sick (referred to as the index date, hereafter), one week later, and two weeks later. Social contact was defined as any physical contact, close-range verbal conversation, or close-proximity contact within 6 feet (1.83 meters) that lasted more than five minutes. Cases reported the number of contacts they had by the following age groups: <1, 1-4, 5–17, 18–29, 30–44, 45–64, and ≥65 years, and by location (home, school, work, or other). To improve the representativeness of our social contact estimates for the broader U.S. population of individuals with medically attended AGE or ARI, contact counts were post-stratification weighted based on the age, sex, and disease-type distributions in the 2023 IBM® MarketScan® Commercial and Medicare databases.

For the transmission models, we used age-stratified social contact matrices derived from both AGE and ARI cases at each of the three study time points, as described previously (Ibiebele et al., 2026). Although rotavirus is an enteric infection, we use combined data from AGE and ARI cases because the number of AGE cases was small in some age groups, resulting in unstable age-specific contact estimates. For example, only four AGE cases were younger than one year, and some age-pair cells contained no observed contacts, resulting in estimated contact rates of zero (Figure S1).

### Rotavirus gastroenteritis hospitalization

We obtained monthly rotavirus gastroenteritis (RVGE) hospitalization rates among children younger than five years from Baker *et al*. and used these data to fit the transmission models (Baker et al., 2019). The data were originally derived from the IBM® MarketScan® Commercial Database, which contains medical claims and encounters for commercially insured individuals younger than 65 years in the U.S. RVGE hospitalizations were identified using ICD-9 code 008.61 (“enteritis due to rotavirus”) and ICD-10 code A08.0 (“rotaviral enteritis”). Hospitalization rates were reported monthly per 10,000 person-years. We fitted the models to the 2001–2006 data, before the introduction of rotavirus vaccination in the U.S. in 2006. This allowed us to examine the influence of illness-related changes in social contact patterns on rotavirus transmission without introducing assumptions about vaccine-induced immunity or making assumptions about potential differences in contact patterns between vaccinated and unvaccinated individuals, as vaccination status was not available in the SickMix data.

### Transmission models

Our mechanistic transmission models followed a susceptible-infected-recovered-susceptible structure to reflect the natural history of rotavirus transmission (**Figure 1**). The framework is compartmental and deterministic. The model was stratified by the following age group to reflect the natural history of rotavirus infection: 0–11 months, 12–23 months, 24–35 months, 36–47 months, 48–59 months, and ≥ 60 months. The ordinary differential equations are provided in Appendix Section 1, and fixed parameter values are listed in Table S1.

**Figure 1.**
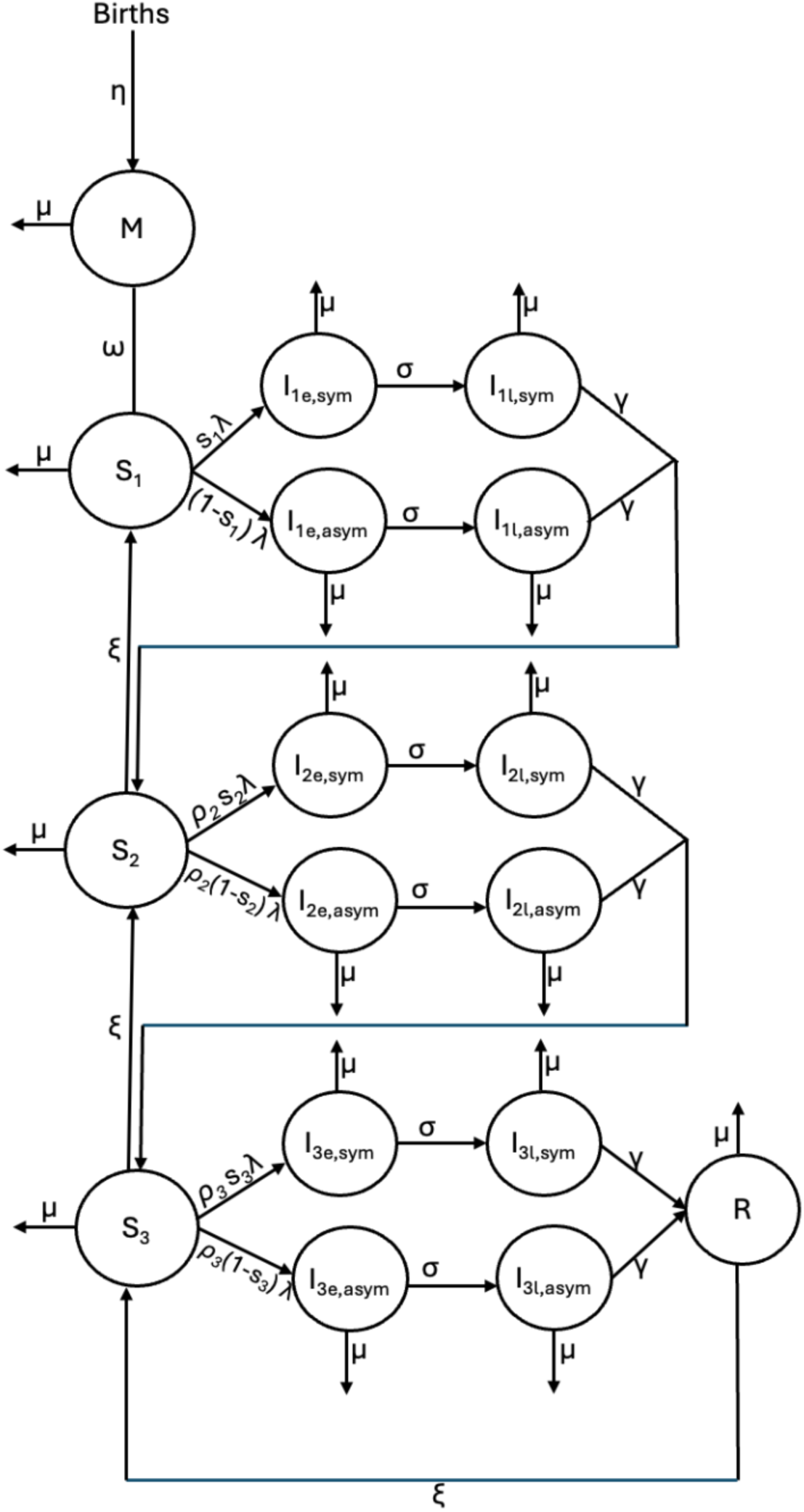
Model framework incorporating temporal contact change during rotavirus infection. The figure shows the first age group as a representation of the full age-structured transmission model. The same structure applies to the remaining age groups, with age-specific conditions illustrated in Appendix Section 1. *M*: maternal immunity. *k* ∈ {1,2,3} denotes primary, secondary, and tertiary infections, respectively. *S_k_*: susceptible to *k* infection. *I_ke_*_,*sym*_: early symptomatic *k* infection. *I_kl_*_,*sym*_: late symptomatic *k* infection. *I_ke_*_,*asym*_: early asymptomatic *k* infection. *I_kl_*_,*asym*_: late asymptomatic *k* infection. *R*: recovered.

We simulated 649,072 individuals, which was the population size of Portland, Oregon from U.S. Census (Ruggles et al., 2025), to represent a population structure from which the SickMix data were collected. The model population’s age distribution and birth rate also reflected those of Portland, Oregon. We set the mortality rate equal to the birth rate so that the simulated population remained dynamically constant. Individuals enter the simulated population with maternal immunity (*M*), which was assumed to wane over 6 months on average (Lee et al., 2024; Pitzer et al., 2024). After maternal immunity wanes, they become susceptible (*S*_1_) to primary infection, which may be symptomatic, with probability *s*_1_, or asymptomatic, with probability 1 − *s*_1_.

The unique aspect of our model is that each infectious phase is divided into two sub-phases (early, *I_e_* vs. late, *I_l_*) to capture temporal variation in social contact patterns over the course of infection. Each infection progresses through an early (*e*) infectious period of three days and a late (*l*) infectious period of seven days for symptomatic infections (*I_1e,sym_* to *I_1l,sym_*) and for asymptomatic infections (*I_1e,asym_* to *I_1l,asym_*) (Bennett et al., 2020; CDC, 2024). The force of infection, *λ*, is a function of transmissibility per contact (β_0_) and the contact matrices representing the early and late phases of symptomatic and asymptomatic infections (Appendix Section 2). Because rotavirus exhibits strong annual seasonality, we incorporated seasonal variation in transmission using a sinusoidal function applied to the force of infection (Appendix Section 2).

After primary infection, individuals can become susceptible again (*S*_2_) and undergo secondary infection, and subsequently tertiary infection, each following the same asymptomatic/symptomatic infectious phases. We used parameters from Velazquez *et al*. to represent naturally acquired immunity against subsequent disease outcomes (Velázquez et al., 1996). Specifically, we assumed that the relative risk of infection decreased with consecutive infections, such that individuals susceptible to a subsequent infection had a lower risk than those susceptible to the preceding infection. We also assumed that the probabilities of developing symptoms were lower for secondary and tertiary infections (*s*_2_and *s*_3_) than for primary infection (*s*_1_). Among symptomatic infections, we assumed that the probabilities of developing moderate-to-severe RVGE were *p_GE_*_|*s*1_, *p_GE_*_|*s*2_, and *p_GE_*_|*s*3_ for primary, secondary, and tertiary infections, respectively, with these probabilities decreasing across consecutive infections. We assumed that partial immunity also waned, such that individuals transitioned to the preceding susceptible compartment, that is, from *S*_2_ back to *S*_1_and from *S*_3_back to *S*_2_. After tertiary infection, individuals enter the recovered (*R*) compartment and develop immunity that wanes over one year on average, after which they transitioned to *S*_3_.

Among individuals with moderate-to-severe RVGE, we assumed that a fraction H was hospitalized. Age-specific hospitalization probabilities were derived from previously published RVGE hospitalization rates and natural history parameters and were held fixed in both models (Table S1). Using these parameters, we simulated the incidence of RVGE hospitalization, as defined in Appendix Section 3.

### Behavior-naïve and behavior-dynamic models and their social contact matrices

Both the behavior-naïve and dynamic models used the same model structure (Figure 1), but different social contact matrices were applied. In SickMix, cases with acute infection reported their social contacts that occurred on the index date, one-week and two-week follow-ups. Two-week follow-up data were used to represent social contact patterns among healthy individuals, as symptoms of common acute infections typically resolve within 14 days (Leung & Hon, 2021; Thompson et al., 2013).

In the behavior-dynamic model, temporal changes in social contact patterns were incorporated by using the contact matrix based on index date to represent social contacts among symptomatic cases in the early phase of infection and one-week follow up data to represent that for the late phase of infection. We assumed the persons with asymptomatic infection exhibited the same contact patterns as uninfected individuals, and thus, we used the social contact matrix at two-week follow up.

In the behavior-naïve model, we assumed that social contacts remain unchanged during acute infection from the social contacts when individuals are well. Thus, we assumed that both symptomatic (*I_ke,sym_*, *I_kl,sym_*, *I_ke,asym_* and *I_kl,asym_*) and asymptomatic cases shared the contact patterns observed among cases at two-week follow-up in the SickMix study.

The SickMix social contact data were originally stratified into seven age groups (<1, 1–4, 5–17, 18–29, 30–44, 45–64, and ≥65 years), whereas the rotavirus transmission model used six age groups (<1, 1, 2, 3, 4, and ≥5 years). To reconcile these differences in age stratification, we first aggregated the SickMix contact data into two age groups (<5 and ≥5 years) for both participants and their contacts and recalculated the corresponding contact matrices (Appendix Section 4 and Figure 2). We calculated each 2×2 matrix in every bootstrap sample of the previously described SickMix analysis and averaged each cell across samples. We then expanded each 2×2 matrix to the six model age groups, so that children in each single-year age group under 5 years had the same total number of daily contacts as participants under 5 years reported.

**Figure 2.**
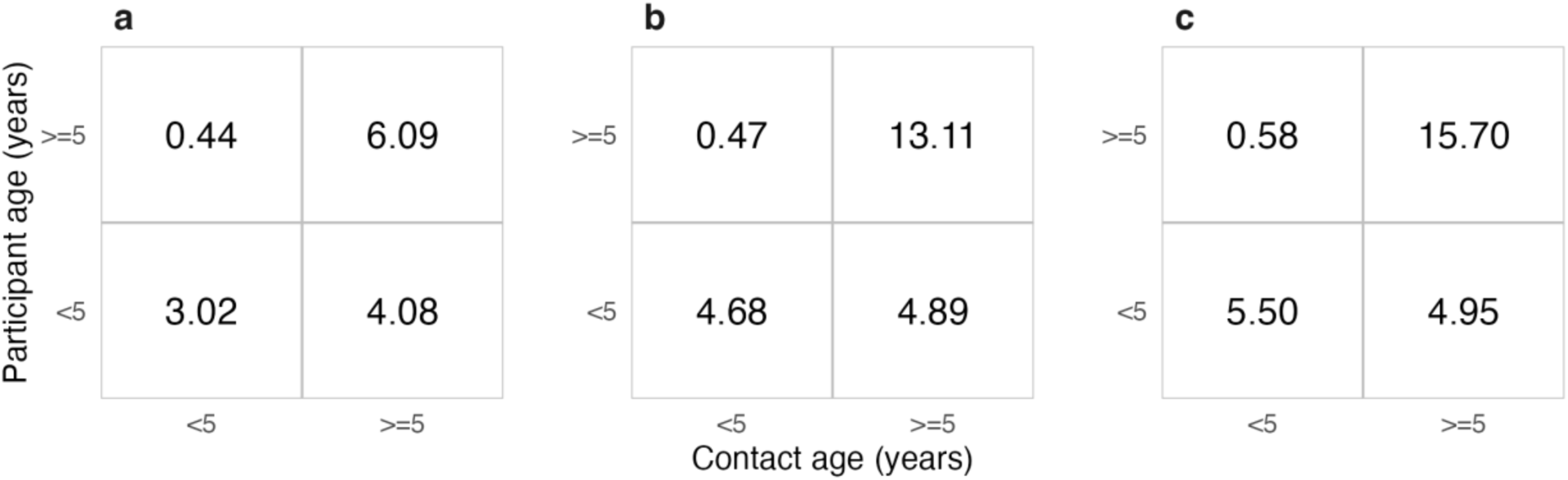
Contact matrices on index day (a, when cases of acute enteric or respiratory infection felt most sick), 1-week (b) and 2-week follow-ups (c). Matrices present the average number of persons (column) with whom a participant (row) had contact.

### Model fitting and parameter estimation

We separately fitted the behavior-naïve and behavior-dynamic models to the monthly RVGE hospitalization rates from July 2001 through June 2006. We defined the model likelihood as the joint probability of the RVGE hospitalization rates in the five single-year age groups under 5 years, assuming independence across age groups (Appendix Section 3). We assumed the rounded observed monthly RVGE hospitalization incidence rates per 10,000 person-years followed a negative binomial distribution, with mean equal to the corresponding model-simulated monthly incidence rates per 10,000 person-years at equilibrium. We chose negative binomial rather than Poisson distribution to account for overdispersion in the observed data (Ver Hoef & Boveng, 2007).

In each model, we used the profile likelihood approach to estimate the following four parameters: the mean transmissibility per contact (β_0_) or the intercept of the sinusoidal function, the amplitude and phase of the sinusoidal function (annual seasonality parameters), and the dispersion parameter (Appendix Section 2). Uncertainty in *β*_0_ was quantified by profile likelihood analysis (Murphy & Van Der Vaart, 2000; Raue et al., 2009; Venzon & Moolgavkar, 1988). We fixed *β*_0_ at a grid of values around the maximum likelihood estimate (MLE), optimized the remaining three parameters using maximum likelihood estimation and calculated the negative log-likelihood (NLL) of each fit. We calculated a threshold as follows: 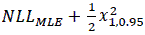, where *NLL*_MLE_ is the model’s NLL at the MLE, and 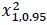 is the 95^th^ quantile of a chi-square distribution with 1 degree of freedom, corresponding to the one parameter fixed in the profile likelihood. We characterized the 95% confidence interval (CI) for β_0_ as the range of grid points for which the profile NLL lay below this threshold and the point estimate as the grid point having the lowest NLL. We used the point estimate, lower and upper confidence bounds to solve for the model’s equilibrium compartment sizes, from which we calculated the model-derived RVGE rate and its CI.

### Non-pharmaceutical interventions (NPIs)

We implemented three NPI scenarios to evaluate their impact on cumulative incidence of RVGE hospitalizations under the fitted behavior-naïve and behavior-dynamic models. First, we simulated a hypothetical quarantine and isolation scenario during the acute phase of infection, in which contact rates for all infected children under five, regardless of the presence of symptoms, were reduced to the number of contacts with household members at home during the acute phase of infection on the index day (referred to as “index-day household contact” hereafter). This simulation represents a hypothetical stay-home intervention in which both symptomatic and asymptomatic infected children were asked to stay home during the acute phase of infection. Although this scenario may not reflect realistic implementation, we included it to explore how different assumptions about social contact reductions influence the estimated intervention impact. Second, we simulated a more realistic intervention, isolation of symptomatic cases under five years of age during the acute phase of infection, by reducing their contact rates to the index-day household contact. Third, we simulated a hypothetical 50% reduction in infectiousness in symptomatic cases of all ages, which represents an intervention such as handwashing (Ejemot-Nwadiaro et al., 2021). Specifically, we multiplied the per-contact transmissibility parameter (β) by 0.5 during both early and late symptomatic infection, while keeping transmissibility during asymptomatic infection and social contact rates unchanged.

Using the estimated β_0_, we simulated rotavirus transmission for 29 days under each intervention scenario and calculated the cumulative RVGE hospitalizations. Each intervention started 14 days before the peak of daily RVGE hospitalizations among children under 5 years. We identified this peak in a simulation without intervention, using the same model and parameter set. The 29-day duration was selected to represent a short-term intervention in an outbreak setting (Tian et al., 2024). We quantified the intervention impact as the relative difference in hospitalizations without versus with the intervention. We obtained point estimates of NPI impact from simulations using the fitted point estimate of *β*_0_ and the corresponding estimates of the other model parameters. We then calculated the 95% CIs by repeating the same intervention impact calculation using the fitted parameter sets corresponding to the lower and upper 95% confidence limits of *β*_0_. We took the lowest and highest impact estimates from these three parameter sets as the bounds of the 95% CI. Because our primary objective was to examine how differences in βo estimates arising from different social contact assumptions influence estimated NPI effectiveness, we propagated uncertainty in βo only. All analyses were performed in R (R Core Team, 2026), and the scripts are available at: https://github.com/EpiModel/SickMix-Rota.

### Ethics approval and informed consent

The original SickMix study protocol was approved by the Kaiser Permanente Interregional Institutional Review Board (IRB), as well as the IRBs of Emory University and Boston University (IRB #2130008). All data were de-identified before analysis, and no additional participant recruitment or primary data collection was conducted.

## Results

### Per-contact transmissibility (β_0_) in the behavior-naïve and behavior-dynamic models

The estimated β_0_ was 0.0230 (95% CI: 0.0208, 0.0254) in the behavior-naïve model and 0.0270 (95% CI: 0.0247, 0.0299) in the behavior-dynamic model. Relative to the behavior-dynamic model, the behavior-naïve model underestimated β_0_ by 15%. The estimated RVGE hospitalization incidence from the behavior-naïve and behavior-dynamic models overall aligned with the observed data, indicating adequate goodness-of-fit of our models (Figure S2).

### NPI impacts in the behavior-naïve and behavior-dynamic models

The estimated impact of NPIs on cumulative RVGE hospitalizations among children under five years of age varied by intervention scenario and model assumptions. Quarantine and isolation of symptomatic and asymptomatic infected children resulted in similar estimated reductions in RVGE hospitalizations under the behavior-naïve (33.9%, 95% CI: 33.7%, 34.0%) and behavior-dynamic (33.5%, 95% CI: 33.5%, 33.6%) models. In contrast, isolation of only symptomatic children resulted in a greater estimated reduction under the behavior-naive model (21.5%, 95% CI: 21.4%, 21.6%) compared to the behavior-dynamic model (18.8%, 95% CI: 18.6%, 18.9%).

**Figure 3.**
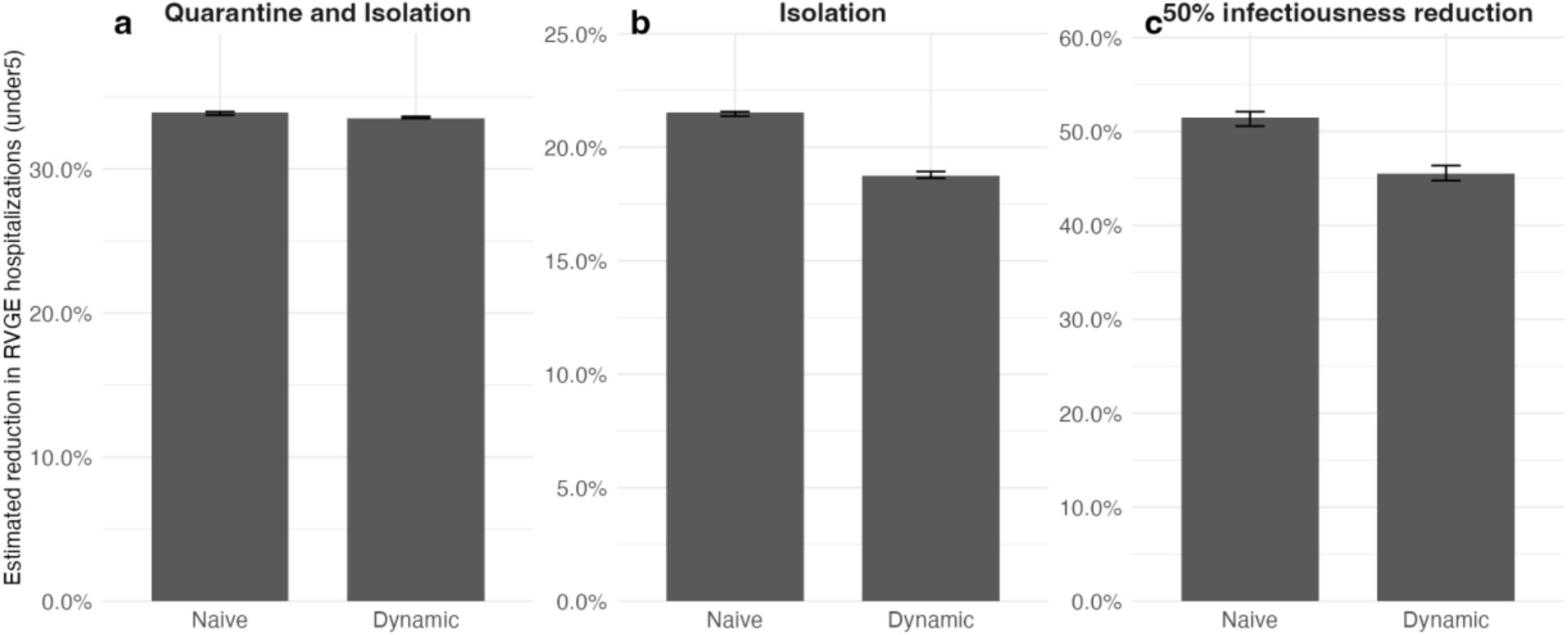
Estimated reduction in hospitalized rotavirus gastroenteritis (RVGE) cases among children under 5 years of age under nonpharmaceutical interventions (NPIs) from the behavior-naïve and behavior-dynamic models. Evaluated NPIs included: (a) quarantine and isolation of symptomatic and asymptomatic cases under 5 years of age, (b) isolation of symptomatic cases under 5 years of age, (c) infectiousness reduction by 50% among symptomatic cases of all ages. Reductions are relative to baselines without intervention, i.e., (cases without NPI – cases under NPI)/(cases without NPI).

Under the behavior-naïve model, 50% infectiousness reductions among symptomatic cases of all ages resulted in a 51.5% (95% CI: 50.6%, 52.1%) reduction in hospitalized RVGE cases under 5 years of age, which was greater than the corresponding estimate under the behavior-dynamic model (45.5%, 95% CI: 44.8%, 46.4%).

Figure S3 shows the estimated reductions in RVGE hospitalizations among individuals aged ≥5 years under the three NPIs. Quarantine and isolation of symptomatic and asymptomatic infected children, as well as isolation of symptomatic children alone, resulted in reductions of 2.0% to 3.4% in both models, with slightly greater reductions in the behavior-dynamic model. In contrast, reducing infectiousness by 50% among symptomatic individuals of all ages had a larger estimated impact in the behavior-naïve model (52.0%, 95% CI: 51.2%, 52.5%) than in the behavior-dynamic model (44.9%; 95% CI: 44.3%, 45.6%), consistent with the findings among children under 5 years of age.

## Discussion

The SickMix study showed that individuals of all ages experiencing acute infections modified their social contact patterns during illness. Using these empirical data, we investigated how different assumptions about social contact patterns during acute infection influence estimates of transmission parameters and NPI effectiveness, using RVGE among children in the U.S. as an illustrative example. Compared with the behavior-dynamic model that incorporated empirically observed reductions in social contacts during acute infection, the behavior-naïve model that ignored these temporal changes underestimated per-contact transmissibility and overestimated the impacts of some NPIs on RVGE hospitalizations. Because social contact rates are a key determinant of the force of infection, our findings suggest that assumptions about illness-related behavioral changes can meaningfully influence transmission model outputs and simulation results.

The importance of incorporating realistic human behaviors into infectious disease transmission models has been widely recognized (Bedson et al., 2021; Funk et al., 2010; Weston et al., 2018), and to do so, many efforts have been made to collect data on social contact patterns across the world. Large-scale contact surveys, such as the POLYMOD study, have provided important evidence on age-specific mixing patterns and have been widely used to parameterize transmission models (Mossong et al., 2008). During the COVID-19 pandemic, repeated cross-sectional and longitudinal contact surveys were conducted in several countries to capture temporal changes in social contact patterns associated with public health interventions and changes in population behavior (Feehan & Mahmud, 2021; Gimma et al., 2022; Wong et al., 2023). And, the GlobalMix study filled the dearth of data from LMICs and demonstrated the importance of local data over projection from high income settings (Nelson et al., 2025). However, most of these studies collected data from the general population rather than specifically examining social contact patterns among individuals experiencing acute illness. Because the behavior of infectious individuals directly influences disease transmission, accurately representing changes in their social contacts over the course of illness is important for transmission modeling. To date, only a few studies have collected longitudinal social contact data from individuals experiencing acute illness. Both the SickMix study in the U.S. and another study in England found substantial reductions in social contacts during illness (Van Kerckhove et al., 2013), while a study in Malawi found relatively small changes in overall contact counts (Glynn et al., 2020). These findings suggest that illness-related changes in social contact patterns may vary depending on populations and settings, highlighting the need for longitudinal contact data from diverse geographic and sociocultural contexts. Such data are essential for understanding how behavioral responses to illness differ across populations and for informing context-specific assumptions in infectious disease transmission models.

Because both models were calibrated to the same pediatric RVGE hospitalization data using the same underlying model structure, differences in estimated transmission parameters primarily reflected differences in the assumed contact patterns during infection. The behavior-dynamic model incorporated reductions in social contacts during symptomatic infection, whereas the behavior-naïve model did not. Thus, the behavior-dynamic model required a higher per-contact transmissibility to reproduce the observed hospitalization patterns, compensating for the lower contact rates during symptomatic infection.

To examine how incorporating illness-related behavioral changes influences estimates of intervention effectiveness, we simulated two types of NPIs: those that altered social contact patterns and those that reduced infectiousness. For NPIs that reduced contact counts, the estimated impact of NPIs differed between the behavior-naïve and behavior-dynamic models, with the magnitude of the difference varying by intervention. Isolation of symptomatic children alone resulted in a greater estimated impact in the behavior-naïve model than in the behavior-dynamic model. This is because the behavior-dynamic model already accounted for naturally-occurring reductions in social contacts during the acute phase of infection, whereas the behavior-naïve model assumed that symptomatic individuals maintained their usual contact rates. As a result, the behavior-naïve model overestimated the benefits of isolation. In contrast, for quarantine and isolation of both symptomatic and asymptomatic infected children, the estimated impacts were similar between the two models. This is because this intervention reduced contact rates among both symptomatic and asymptomatic infected children, and the reduction in contact rates among asymptomatic children was identical between the two models, resulting in a smaller overall difference in intervention-induced contact reductions between the models. Differences in the estimated impacts of these NPIs between the two models were relatively small, potentially because they targeted children under five years of age, who had fewer social contacts with non-household members compared to older, school-aged children in the SickMix data (Ibiebele et al., 2026). For infectious diseases such as influenza, in which school-aged children may play an important role in transmission, assumptions about illness-related changes in social contacts may have a greater influence on estimated NPI effectiveness. These findings suggest that accounting for illness-related behavioral changes may be particularly important when evaluating interventions targeting age groups with higher contact rates.

In addition to interventions that reduced social contacts, we simulated an NPI that reduced infectiousness by 50% among symptomatic individuals of all ages. Similar to the isolation intervention, this intervention resulted in a greater estimated reduction in RVGE hospitalizations in the behavior-naïve model than in the behavior-dynamic model. One possible explanation is that symptomatic individuals contributed a greater proportion of overall transmission in the behavior-naïve model, as they were assumed to maintain their usual contact rates during infection. Consequently, reducing infectiousness among symptomatic individuals may have had a greater impact in the behavior-naïve model, despite its lower estimated per-contact transmissibility.

This work has several limitations. First, given that the AGE-only matrices were unstable due to few participants and contacts in certain age groups, we did not run a sensitivity analysis using those matrices (Figure S1). Although it may have been possible to recalculate the AGE-only matrices using the binary age grouping (<5 vs. ≥5 years), as in the current analysis, combining the <1 and 1–4 year participant groups and then reattributing contacts across single-year age bins within the <5 group would introduce additional complexity and assumptions. Given that running the model with these sparse and unstable matrices may not be informative, we did not pursue this analysis. Second, converting single-year contact rates for mixing involving ages 0–4 years from the 2×2 matrix (<5 vs. ≥5 years) may have oversimplified contact heterogeneity within these age groups, which are important for rotavirus transmission. Third, although the contact data were post-stratification weighted to match the age, sex, and disease-type distribution of IBM® MarketScan® Commercial Database enrollees, from which the disease outcome data were derived, other factors such as employment status could not be adjusted for. Fourth, we propagated uncertainty in the estimated per-contact transmissibility (βo) but did not independently account for uncertainty in other model parameters or contact matrices. The relatively narrow uncertainty intervals for the estimated NPI impacts suggest that the percentage reductions in RVGE hospitalizations were relatively insensitive to the evaluated variation in βo. Although a more comprehensive uncertainty analysis would be desirable to quantify the overall uncertainty in NPI impact estimates, our primary objective was to understand how different assumptions about social contact patterns during acute infection influence estimated NPI effectiveness, rather than to precisely quantify the effectiveness of specific NPIs. Finally, due to data availability, our models were fitted to RVGE hospitalization data among children under five years of age only. Although the magnitude of the estimated NPI impacts among individuals aged ≥5 years should be interpreted with caution, differences in estimated NPI impacts between the two models remain informative, as both models shared the same age-specific parameter assumptions.

By incorporating longitudinal contact data from SickMix, our study showed that even when models reproduced the same observed RVGE incidence, different assumptions about illness-related changes in social contacts can lead to different estimates of per-contact transmissibility and NPI effectiveness. Furthermore, the magnitude of these differences depends on the intervention mechanism and the population targeted. These findings reinforce recommendations to integrate empirical behavioral data into infectious disease models and highlight the importance of accounting for illness-related behavioral changes when interpreting model-based estimates of intervention impacts.

## Data Availability

Aggregated social contact data from SickMix are available at https://github.com/KayokoShioda/SickMix. The scripts for rotavirus transmission modeling are available at https://github.com/EpiModel/SickMix-Rota

## Acknowledgement

This research was supported by the United States National Science Foundation (NSF) Incorporating Human Behavior in Epidemiological Models (IHBEM) grant (2327697). This study was also made possible by cooperative agreement CDC-RFA-FT-23-0069 from the CDC’s Center for Forecasting and Outbreak Analytics. The funders of the study had no role in study design, data collection, data analysis, data interpretation, or writing of the report.

## CRediT authorship contribution statement

Dehao Chen: Formal analysis, Methodology, Visualization, Writing – original draft, Writing – review & editing. Anne Shapiro: Formal analysis, Methodology, Validation, Writing – review & editing. Jessica Ibiebele: Formal analysis, Methodology, Validation, Writing – review & editing. Judy L. Donald: Data curation, Project administration, Writing – review & editing. Mark A. Schmidt: Conceptualization, Data curation, Funding acquisition, Project administration, Supervision, Writing – review & editing. Samuel M. Jenness: Conceptualization, Formal analysis, Funding acquisition, Methodology, Resources, Software, Supervision, Validation, Visualization, Writing – review & editing. Benjamin A. Lopman: Conceptualization, Funding acquisition, Methodology, Project administration, Resources, Supervision, Validation, Writing – review & editing. Kayoko Shioda: Conceptualization, Data curation, Formal analysis, Funding acquisition, Methodology, Project administration, Resources, Supervision, Validation, Visualization, Writing – original draft, Writing – review & editing.

## Appendix

### 1. Mechanistic model framework’s ordinary differential equations

The equations below represent a generic age-indexed (*i*) form of the transmission model, with conditions for selected age groups. Specifically, the maternal immunity compartment *M* exists only in the first age group (*i* = 1). For the first age group, there is no aging inflow from *i* − 1. For the second age group, the inflow into *S*_1,*i*_ is modified to *a* * (*M_i_*_−1_ + *S*_1,*i*−1_), because individuals aging out of maternal immunity and primary susceptibility in the first age group both enter *S*_1_. For intermediate age groups, the standard aging inflow term *a* * X*_i_*_−1_ applies. For the final age group, there is no aging out.

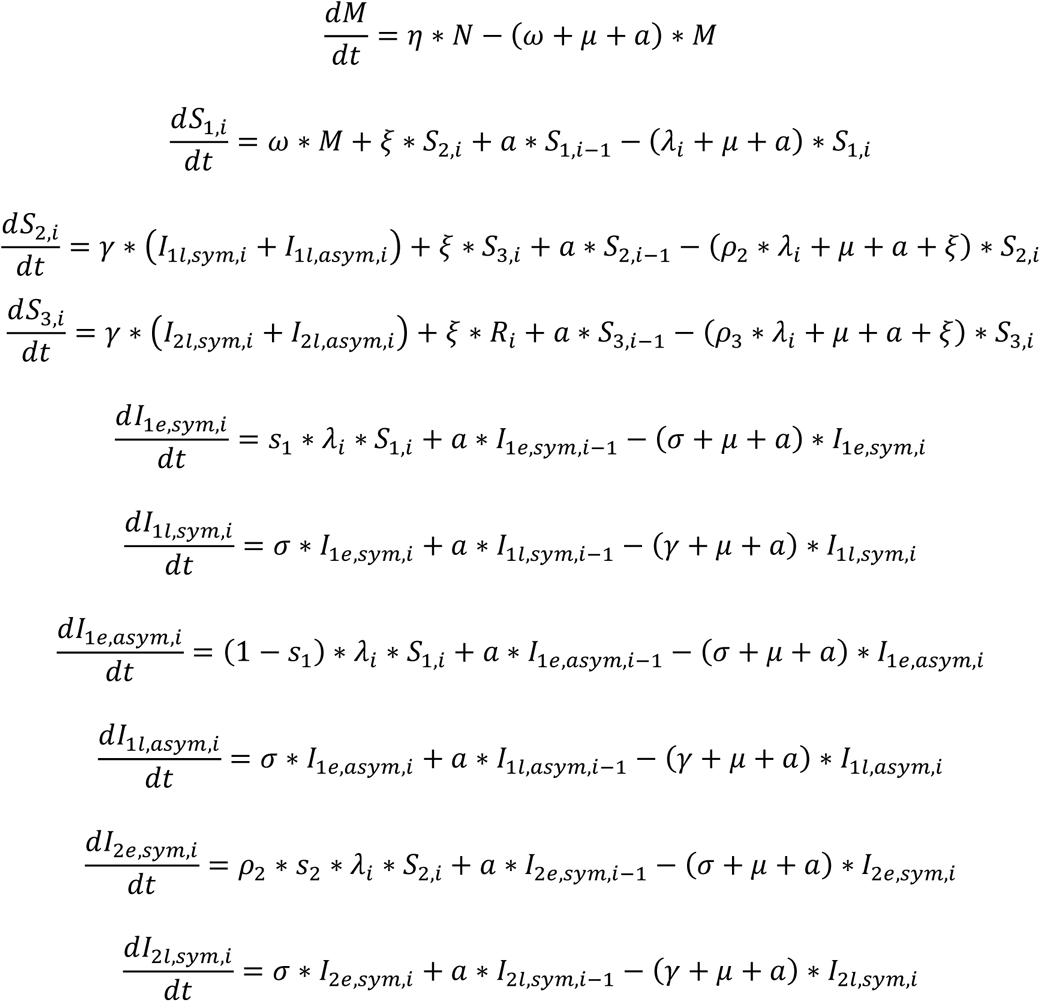

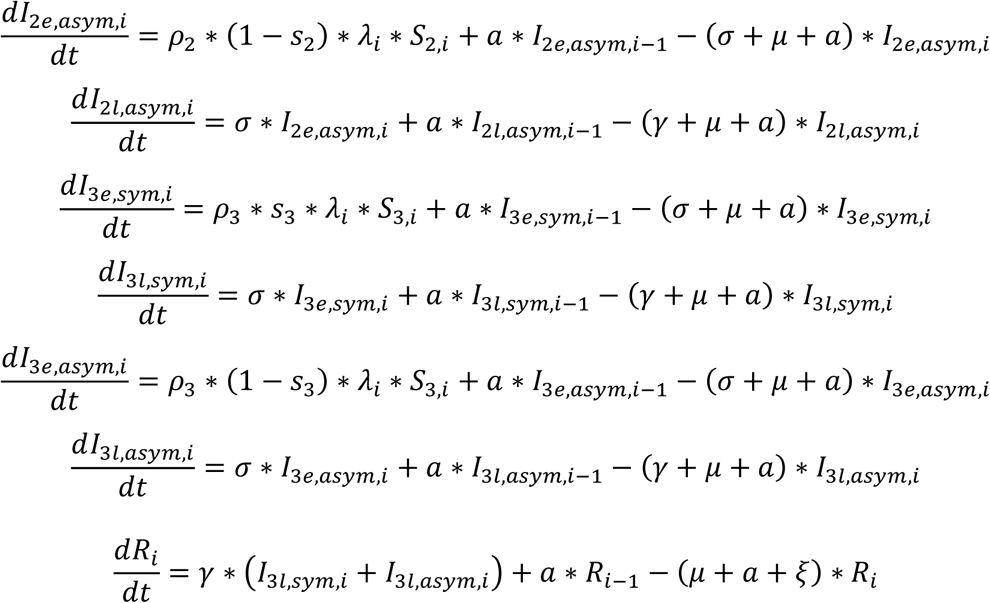

### 2. Definition of force of infection (FOI)

We used stage-specific contact matrices 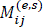, 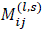, 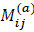 to represent contact patterns during early symptomatic (*I_ie_*_,*sym*_(*t*)), late symptomatic (*I_il_*_,*sym*_(*t*)), and asymptomatic 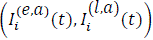 infections, respectively, where *i* indexes the age group of the infectious contact source and j indexes the age group of the contact recipient. Unlike conventional contact matrix formulations in which survey participants are implicitly treated as susceptible contact recipients, we treated SickMix participants as the sources of infectious contact. Accordingly, we parameterized the daily force of infection (FOI) experienced by children in age group j (j ∈{0 − 11 months, 12 − 23 months, 24 − 35 months, 36 − 47 months, 48 − 59 months}) as:

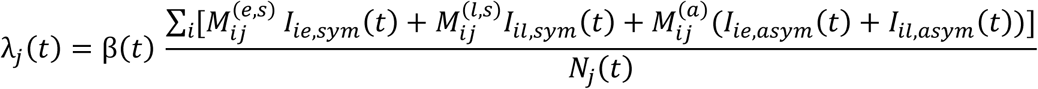

Here, *N*_j_(*t*) is the total model population size in recipient age group j on *t*. We defined the state-specific numbers of infectious individuals in age group *i* as:

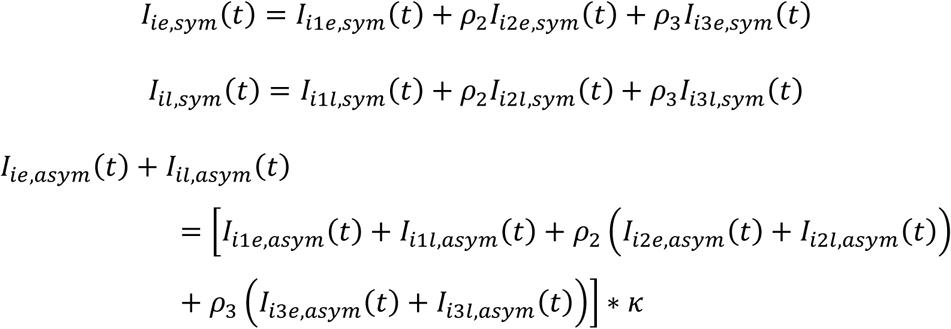

We modeled seasonal variation in transmission using a sinusoidal function:

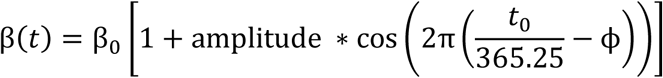

Where *t*_0_ is the day within the current year and is reset every 365.25 days.

### 3. RVGE hospitalization incidence simulation and likelihood definition

We defined the simulated age-specific daily incidence for hospitalization from rotavirus gastroenteritis (RVGE) as

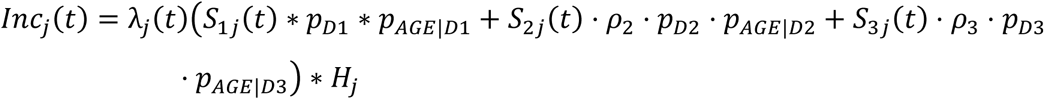

Based on the daily incidence, we calculated the monthly incidence per 10^4^ person years for age group j in month *m* as:

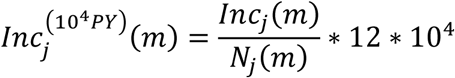

Where

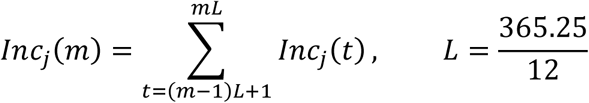

We fitted the model to the observed monthly RVGE hospitalization incidence by aligning each observed calendar month *k* = 1, …, *M* (*M* = 60 in our data) with the corresponding equilibrium model month *m* = *max*(*m*) − 60 + *k*, where *m* indexes simulated months. For each age group j, we assumed the observed monthly incidence *Obs*. *inc*_j,*k*_ followed a negative binomial distribution with mean equal to the equilibrium monthly incidence per 10^4^ person years, 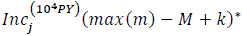, and dispersion parameter *φ*\*. The log-likelihood was defined as:

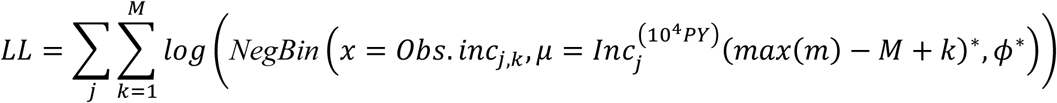

### 4. Recalculation of SickMix social contact matrices to match the age structure of the rotavirus transmission model

To align the SickMix contact matrices with the age structure used in the rotavirus transmission model, we used binary age grouping (<5 vs. ≥5 years) for both participants and contacts and recalculated the matrices. We further disaggregated the contact rates for children under 5 years into single-year age groups (0, 1, 2, 3, and 4 years) to match the age groups used in the model. To do this, we distributed the contact rates from the 2×2 matrix across the corresponding single-year cells. In the expanded matrix, each model age group kept the total daily contacts that participants in the corresponding 2×2 age group reported with people under 5 years and with people aged ≥5 years. Specifically, the cell corresponding to the <5–<5 contact rate in the 2×2 contact matrix was distributed uniformly across the 25 cells representing all pairwise combinations of the five single-year age groups (0–4 years), with each new cell assigned 1/5 of the original value so that the five cells in each row summed to the original <5–<5 contact rate. Similarly, the cell for the ≥5–<5 contact rate was distributed uniformly across the five cells corresponding to each single-year age in the <5 group, so that the five derived cells summed to the original contact rate. Each single-year age group under 5 years was assigned the full <5–≥5 contact rate. Using the same approach, we also derived a matrix of cases’ contacts with household members on the index day, which was used to simulate the isolation and quarantine interventions (see “Non-pharmaceutical interventions (NPIs)”).

**Table S1.**
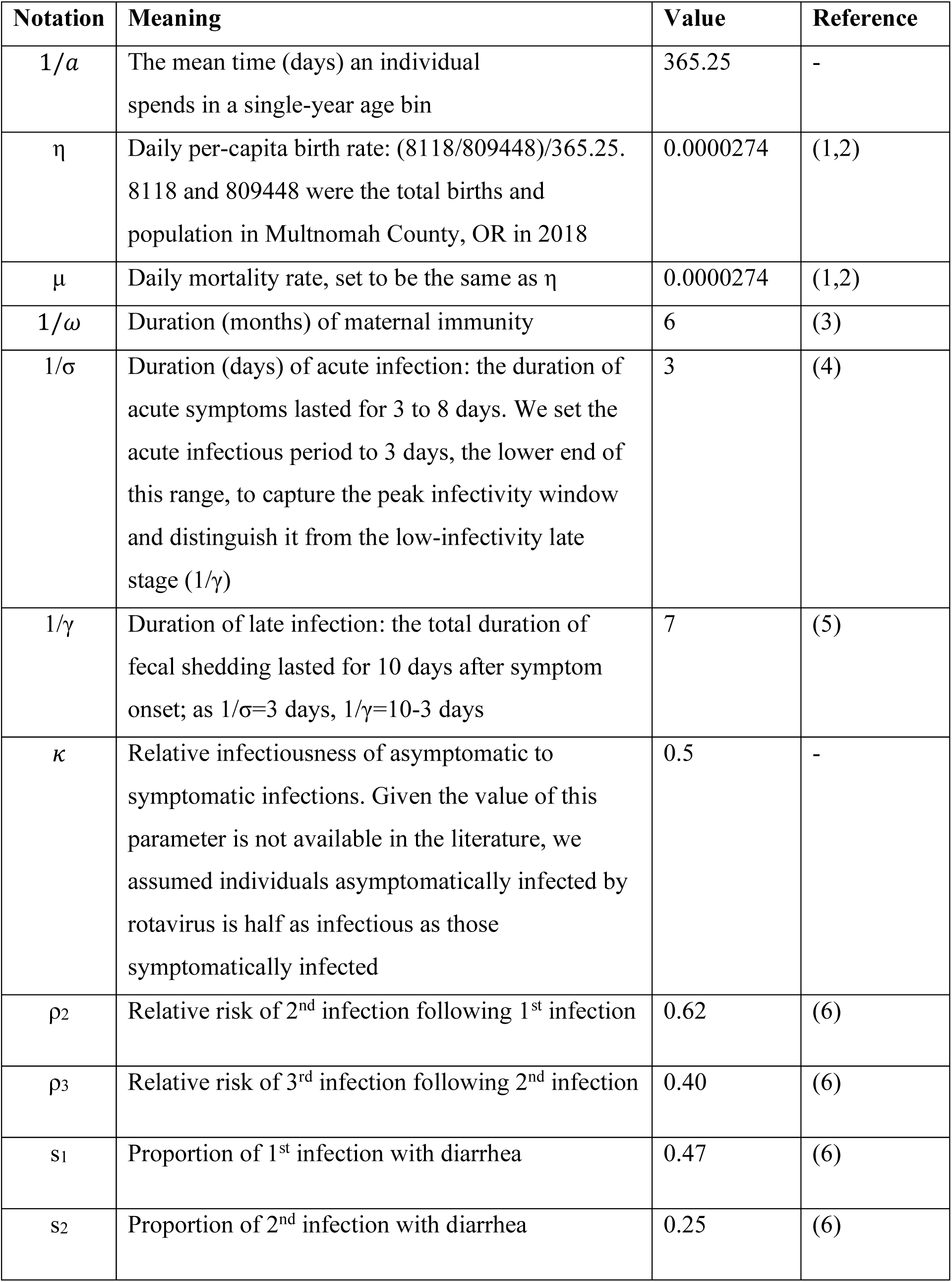
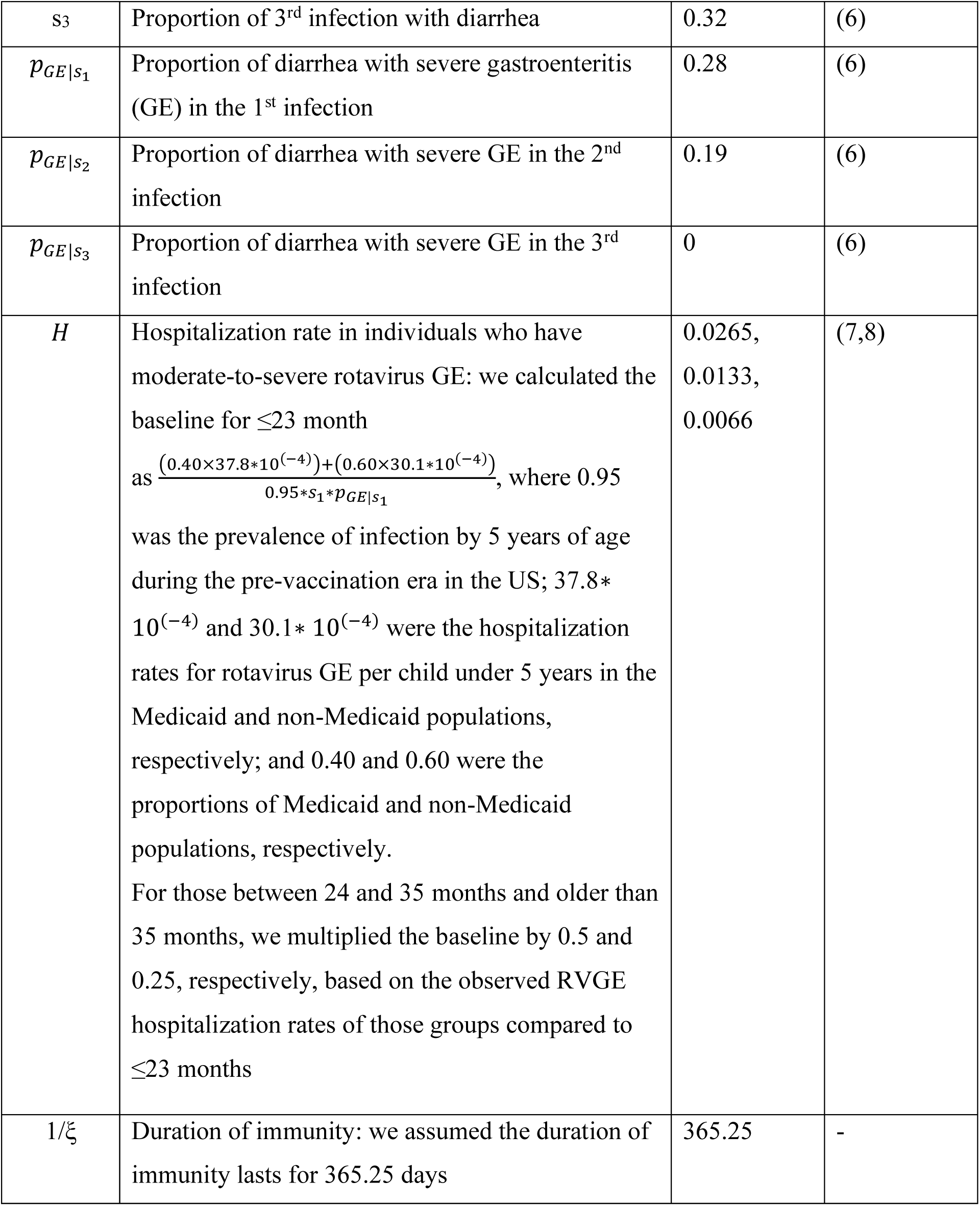
Fixed parameters for a behavior-informed mechanistic model of rotavirus transmission.

| **Notation** | **Meaning** | **Value** | **Reference** |
|---|---|---|---|
| 1/*a* | The mean time (days) an individual spends in a single-year age bin | 365.25 | - |
| η | Daily per-capita birth rate: (8118/809448)/365.25. 8118 and 809448 were the total births and population in Multnomah County, OR in 2018 | 0.0000274 | (1,2) |
| μ | Daily mortality rate, set to be the same as η | 0.0000274 | (1,2) |
| 1/*ω* | Duration (months) of maternal immunity | 6 | (3) |
| 1/σ | Duration (days) of acute infection: the duration of acute symptoms lasted for 3 to 8 days. We set the acute infectious period to 3 days, the lower end of this range, to capture the peak infectivity window and distinguish it from the low-infectivity late stage (1/γ) | 3 | (4) |
| 1/γ | Duration of late infection: the total duration of fecal shedding lasted for 10 days after symptom onset; as 1/σ=3 days, 1/γ=10-3 days | 7 | (5) |
| *κ* | Relative infectiousness of asymptomatic to symptomatic infections. Given the value of this parameter is not available in the literature, we assumed individuals asymptomatically infected by rotavirus is half as infectious as those symptomatically infected | 0.5 | - |
| ρ<sub>2</sub> | Relative risk of 2<sup>nd</sup> infection following 1<sup>st</sup> infection | 0.62 | (6) |
| ρ<sub>3</sub> | Relative risk of 3<sup>rd</sup> infection following 2<sup>nd</sup> infection | 0.40 | (6) |
| s<sub>1</sub> | Proportion of 1<sup>st</sup> infection with diarrhea | 0.47 | (6) |
| s<sub>2</sub> | Proportion of 2<sup>nd</sup> infection with diarrhea | 0.25 | (6) |
| s<sub>3</sub> | Proportion of 3<sup>rd</sup> infection with diarrhea | 0.32 | (6) |
| *p*<sub>*GE*\|*s*<sub>1</sub></sub> | Proportion of diarrhea with severe gastroenteritis (GE) in the 1<sup>st</sup> infection | 0.28 | (6) |
| *p*<sub>*GE*\|*s*<sub>2</sub></sub> | Proportion of diarrhea with severe GE in the 2<sup>nd</sup> infection | 0.19 | (6) |
| *p*<sub>*GE*\|*s*<sub>3</sub></sub> | Proportion of diarrhea with severe GE in the 3<sup>rd</sup> infection | 0 | (6) |
| *H* | Hospitalization rate in individuals who have moderate-to-severe rotavirus GE: we calculated the baseline for ≤23 month as $\frac{(0.40\times37.8*10^{(-4)})+(0.60\times30.1*10^{(-4)})}{0.95*s_1*p_{GE\|s_1}}$, where 0.95 was the prevalence of infection by 5 years of age during the pre-vaccination era in the US; 37.8\* 10<sup>(−4)</sup> and 30.1\* 10<sup>(−4)</sup> were the hospitalization rates for rotavirus GE per child under 5 years in the Medicaid and non-Medicaid populations, respectively; and 0.40 and 0.60 were the proportions of Medicaid and non-Medicaid populations, respectively.<br>For those between 24 and 35 months and older than 35 months, we multiplied the baseline by 0.5 and 0.25, respectively, based on the observed RVGE hospitalization rates of those groups compared to ≤23 months | 0.0265, 0.0133, 0.0066 | (7,8) |
| 1/ξ | Duration of immunity: we assumed the duration of immunity lasts for 365.25 days | 365.25 | - |

**Figure S1.**
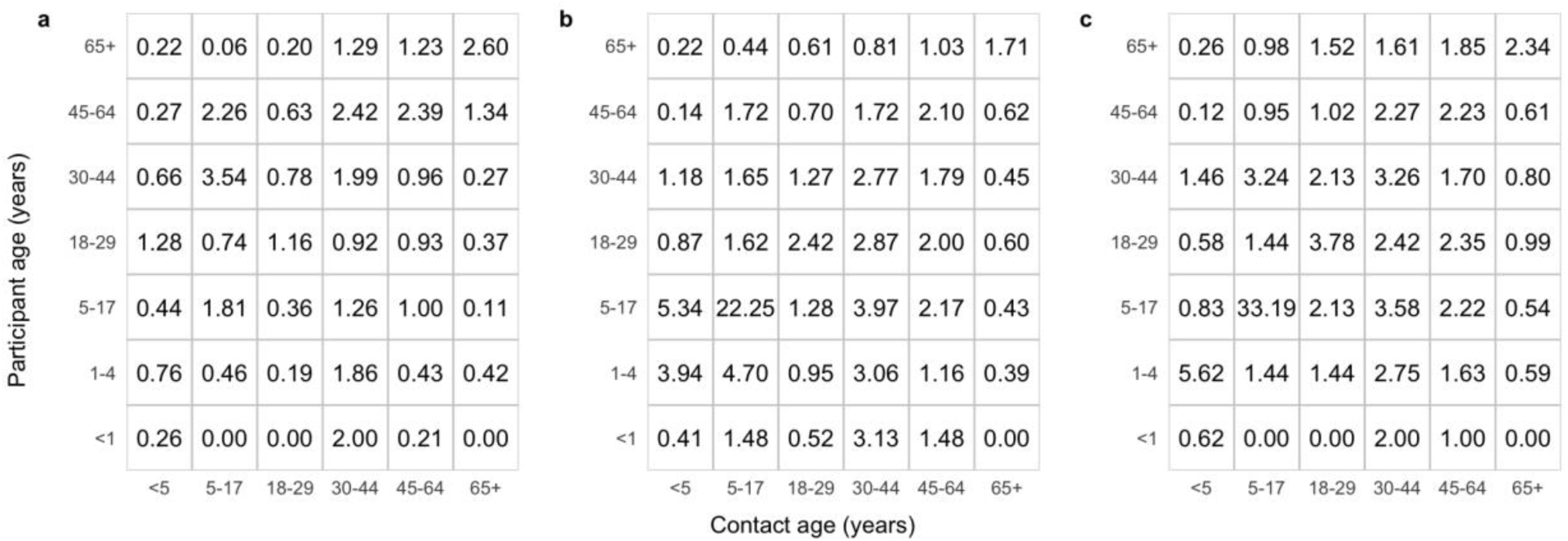
Contact matrices on index day (a, when cases of acute enteric infection felt most sick), 1-week (b) and 2-week follow-ups (c). Each matrix represented the average daily number of contacts between cases in each age group (row) and contacts in each age group (column), across all contact locations.

**Figure S2.**
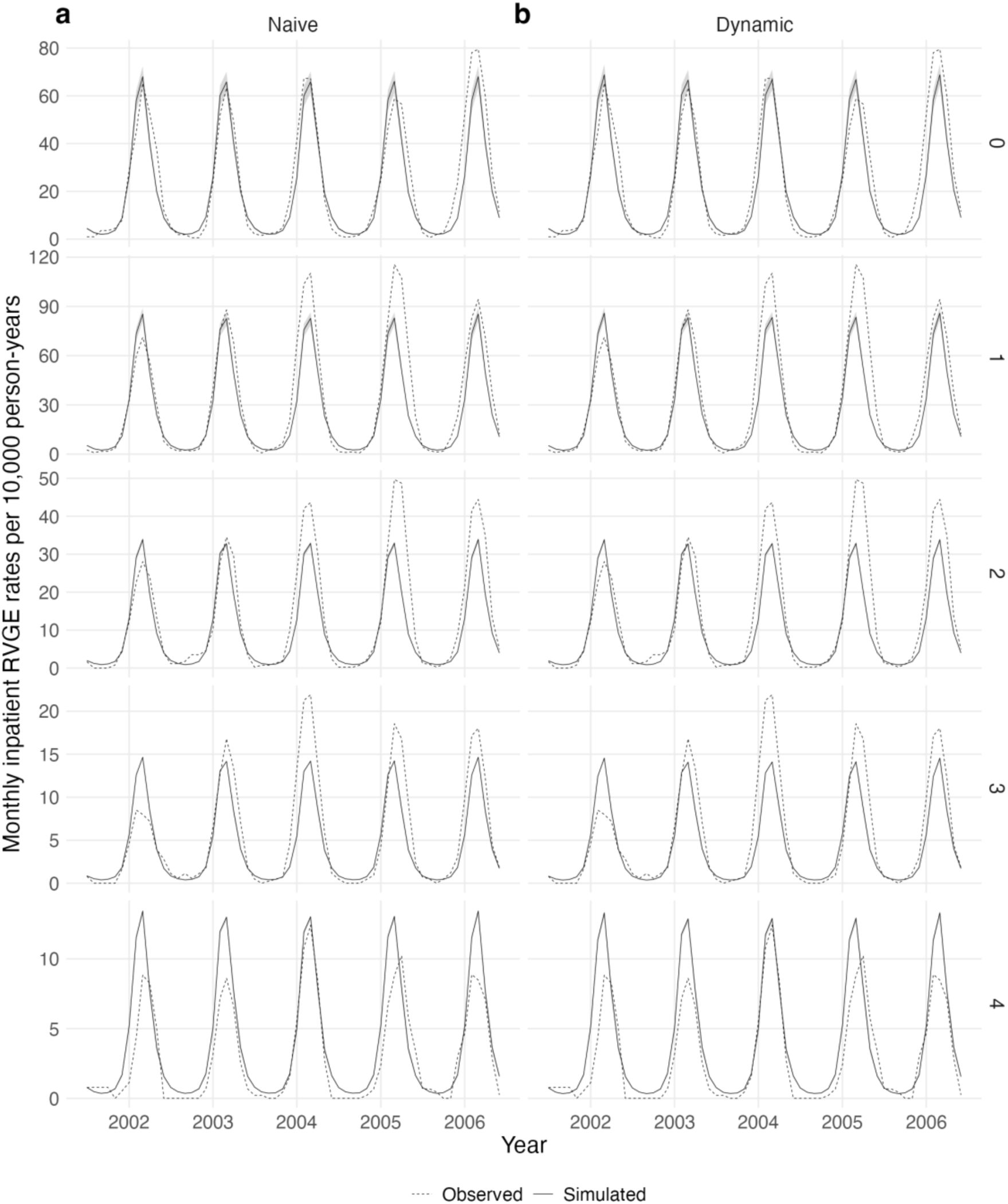
Observed and simulated monthly inpatient RVGE rates per 10,000 person-years from the naïve (a) and dynamic (b) models, July 2001-June 2006, children under five years. Gray shade represents the 95% confidence interval of the simulated rate.

**Figure S3.**
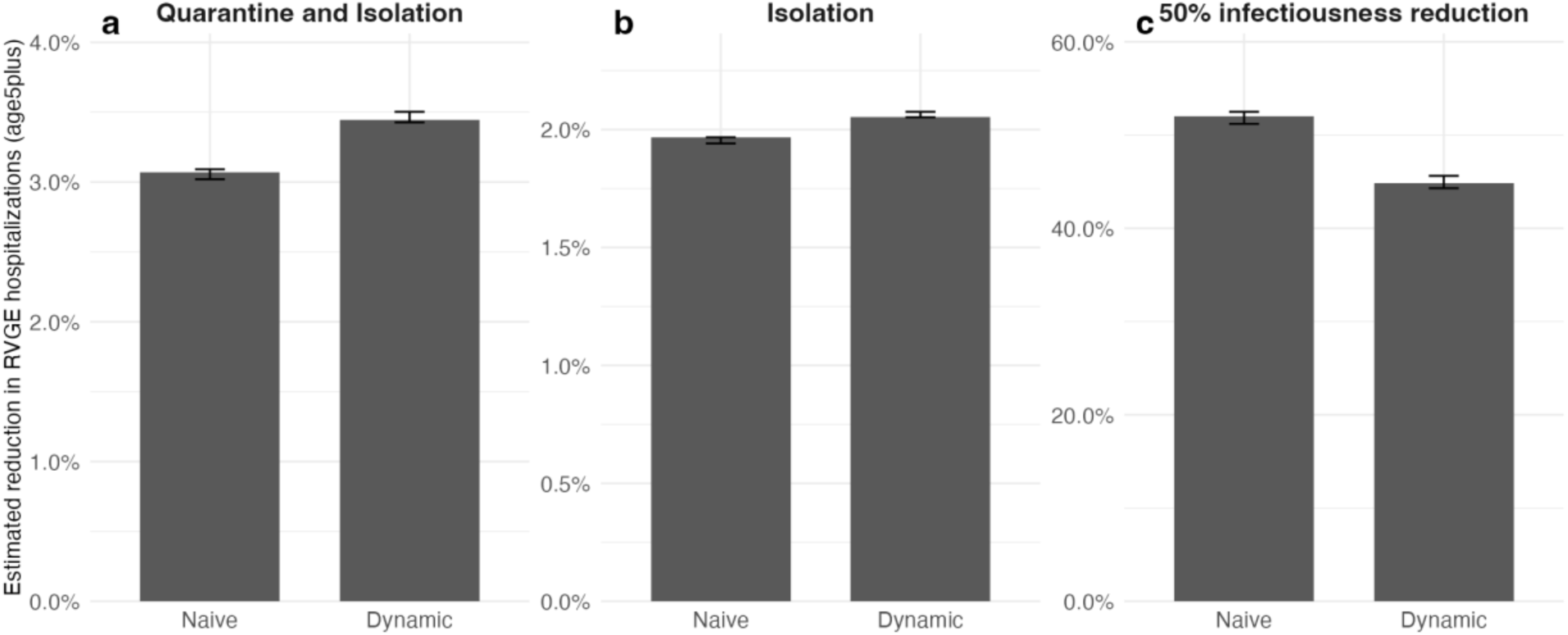
Estimated change in inpatient rotavirus gastroenteritis (RVGE) cases in individuals older than 5 years under nonpharmaceutical interventions (NPIs) from the behavior-naïve (Naive) and behavior-dynamic (Dynamic) models. NPIs included: (a) quarantine and isolation of all children under 5 years of age, (b) isolation of symptomatically infected children under 5 years of age, and (c) infectiousness reduction by 50% in symptomatically infected individuals of all ages. Change = (cases without NPI – cases under NPI)/(cases without NPI).

